# Amygdala Subregion Atrophy in Parkinson’s Disease is associated with Visual Hallucinations and Cognitive Impairment

**DOI:** 10.64898/2026.12.12.26370329

**Authors:** Ajay Konuri, Jack Anderson, Lachlan Churchill, Anna Ignatavicius, Glenda Halliday, Simon JG Lewis, Ramon Landin-Romero, Elie Matar

## Abstract

**Background:** The amygdala is implicated in the non-motor manifestations of Parkinson’s disease (PD), but the longitudinal changes and clinical associations of its subregions remain unclear.

**Methods:** We examined whole-amygdala and subregional volumes in 468 participants with PD and 165 healthy controls, including 228 with longitudinal imaging. Subregions comprised the superficial cortex-like laminated region (sCLR), basolateral amygdala (BLA) and centromedial amygdala (CMA). We assessed associations with visual hallucinations (VH), cognitive impairment and clinical subtypes defined by motor and non-motor burden.

**Results:** Baseline volumes did not differ between PD and controls. Whole-amygdala volume declined more rapidly in PD (group-by-time interaction, p=0.005). Longitudinally, all three subregions declined within PD, but only BLA declined faster than controls (p_FDR_=0.019). Participants developing VH within five years of diagnosis had smaller baseline CMA volumes than those remaining VH-free (d=−0.33, p_FDR_=0.013). Early cognitive impairment was associated with smaller whole-amygdala volume (d=−0.24, p=0.038). In participants initially free of the respective symptoms, lower baseline CMA and sCLR volumes were associated with incident VH (HR per SD lower volume 1.30 and 1.29; both p_FDR_=0.002) and incident cognitive impairment (sCLR: HR=1.25 p_FDR_=0.015; CMA: HR=1.26 p_FDR_=0.015). All three subregions were smaller in intermediate and diffuse-malignant than in mild motor dominant PD.

**Conclusions:** Lower baseline CMA was associated with early VH and lower sCLR and CMA volumes predicted the onset of both cognitive impairment and VH. These findings support examining the amygdala at a subregional level to better understand the structural correlates of clinical heterogeneity and the emergence of non-motor manifestations in PD.

**What is already known on this topic:** Non-motor symptoms such as visual hallucinations and cognitive impairment vary widely in timing and severity across patients with Parkinson’s disease (PD). Among limbic structures, the amygdala is affected early by Lewy pathology, and post-mortem studies have linked Lewy body deposition in specific amygdala nuclei to visual hallucinations. This subregional association has not been examined *in vivo*. Recently, large multicentre neuroimaging studies have also associated smaller whole amygdala volume with poorer cognition in PD.

**What this study adds:** Most previous imaging studies treated the amygdala as a single uniform structure, limiting our understanding of subregional involvement in early PD. In a large longitudinal cohort of early PD, we show that amygdala volume declines over time, with faster loss than in controls in the basolateral subregion. Lower centromedial volume was associated with early visual hallucinations, independent of global cognition, and lower superficial and centromedial volumes predicted the onset of both hallucinations and cognitive impairment.

**How this study might affect research, practice and policy:** Research in PD has increasingly focused on understanding clinical heterogeneity, patient stratification and identifying neuroimaging correlates of symptom manifestations. This study adds to the neuroimaging literature by identifying amygdala subregional volumes as candidate structural markers for early hallucinations and cognitive impairment. These imaging correlates could inform patient selection and enrichment in clinical trials targeting non-motor manifestations.

## Introduction

Parkinson’s disease (PD) is the fastest growing neurological disorder worldwide^1^ and is characterised by presence of intracytoplasmic aggregates of α-synuclein referred to as Lewy bodies and variable degrees of cell loss across specific brain regions^2^. Although degeneration of the substantia nigra pars compacta underlies the characteristic motor impairments, non-motor symptoms including visual hallucinations (VH), cognitive impairment, hyposmia, autonomic dysfunction, REM sleep behaviour disorder (RBD), anxiety, and depression contribute substantially to disability especially in later stages of the disease.^3^ Such symptoms may precede motor onset or emerge during the disease course, and their early presence is associated with more aggressive clinical subtypes of PD.^4,5^ The variable timing and expression of non-motor features highlight the need to understand the regional patterns of neurodegeneration underlying clinical heterogeneity.

The amygdala has been consistently implicated in the non-motor manifestations of PD and is among the earliest limbic structures to accumulate Lewy pathology in PD across several staging schemes and propagation models, including those emphasising early olfactory–limbic involvement.^6–8^ Its extensive connectivity with olfactory, autonomic, attentional and visual processing networks positions it to contribute to several non-motor symptoms.^9–11^ Neuropathological studies have linked increased amygdala Lewy body burden to VH,^12–14^ while *in vivo* imaging has identified associations between VH and reduced amygdala volume independent of cognition and disease severity^15^, and with altered functional connectivity between amygdala and attentional networks.^16^ Structural changes in the amygdala have also been associated with cognitive dysfunction, with a large multicentre imaging study demonstrating an association between smaller bilateral amygdala volumes and poorer global cognitive performance.^17^ However, much of this imaging work has treated the amygdala as a single structure, potentially obscuring regional differences in vulnerability and their clinical associations.

The amygdala is structurally and functionally heterogeneous, comprising interconnected nuclei with distinct patterns of anatomical connectivity and functional roles. These nuclei are conventionally grouped into three major subregions: the basolateral amygdala (BLA), superficial cortex-like laminated region (sCLR), and centromedial amygdala (CMA).^18–20^ The BLA integrates convergent sensory and associative cortical input and maintains dense reciprocal connections with the prefrontal cortex, thalamus, hippocampus and visual association areas, supporting learning, memory and decision-making.^21^ The sCLR is embedded within olfactory and social-processing circuitry, receiving direct input from olfactory bulb and anterior olfactory nucleus^22^. By contrast, the CMA functions as the amygdala’s principal output system, receiving dense input from other regions of the amygdala and projecting to the hypothalamus, brainstem and autonomic centres to mediate behavioural and autonomic responses.^21,22^ Post-mortem mapping indicates that Lewy pathology is not uniformly distributed within the amygdala and pathological burden is concentrated in specific nuclei with relative sparing of others.^12,23^ This anatomical and pathological heterogeneity raises the possibility that differential involvement of amygdala subregions contributes to the clinical heterogeneity of PD.

Studies have recently begun to examine subregional degeneration across neurodegenerative conditions^24–31^ although this work has largely been cross-sectional. In PD, a modest-sized cross-sectional study linked selective amygdala subregional atrophy to cognitive impairment.^28^ Yet, how subregional volumes change over time and relate to clinical heterogeneity and the emergence of non-motor symptoms, particularly VH, remains unclear. Building on our prior work identifying amygdala atrophy as a critical structural correlate of VH across the Lewy body disease continuum,^32^ we therefore examined whole and subregional amygdala changes in a large, longitudinally characterised cohort of early PD. First, we sought to characterise subregional amygdala volumes in PD relative to healthy controls (HC), both cross-sectionally and longitudinally. Second, we tested whether specific subregions within amygdala are selectively associated with early manifestations of VH and cognitive impairment. Third, we determined whether these subregional volumes could differentiate individuals with higher clinical burden, with the aim of identifying structural correlates that could contribute to future markers of disease progression in individuals with a more aggressive disease course.

## Methods

### Participants

Participants were selected from the Parkinson’s Precision Medicine Initiative (PPMI), a longitudinal neuroimaging cohort of individuals with PD and HC. All scanning sites acquired high-resolution 3D T1-weighted sequences using standardised protocols covering the entire brain, including the cortex and cerebellum; detailed acquisition parameters are available in the PPMI MRI Operations Manual (https://www.ppmi-info.org/sites/default/files/docs/archives/PPMI-MRI-Operations-Manual-V7.pdf). T1-weighted scans were downloaded in June 2026 and clinical data on 13 April 2026. Longitudinal analyses used all available MRI timepoints, with time modelled continuously as years from first MRI.

### MRI Harmonisation and Processing

T1 weighted MRIs were segmented into cortical and subcortical parcellations using the standard FreeSurfer v7.3.2 recon-all pipeline.^33^ Amygdala nuclei were then parcellated into lateral, basal, accessory basal, central, medial, cortical and paralaminar nuclei; and cortico-amygdaloid transition (CAT) and anterior amygdaloid areas (AAA) using the FreeSurfer automated hippocampal and amygdala segmentation.^34^ To account for scanner-related variation across multiple sites, regional volumes were harmonised using longCombat (R package v2.1), a longitudinal extension of the ComBat framework that removes additive and multiplicative batch effects while preserving within-participant trajectories.^35^ Scanner manufacturer (Siemens, GE, Philips) was modelled as the batch variable, with years from first MRI as the time covariate and participant as a random effect. Multivariate cross-sectional and slope based longitudinal outliers were excluded (74 PD and 15 HC; Supplementary Methods). Remaining harmonised volumes were adjusted for total intracranial volume, age at scan and sex using linear regression.

### Amygdala Subregions

Amygdala nuclei were grouped into three anatomical subregions based on the literature (reviewed in the Introduction). AAA, cortical nucleus and CAT constituted the sCLR. The BLA comprised the lateral, basal, accessory basal and paralaminar nuclei and the CMA comprised the central and medial nuclei. Bilateral regional measures were generated by averaging left and right homologous volumes.

### Clinical Outcomes

Clinical assessments and the definitions of VH and cognitive impairment are detailed in the Supplementary Methods. To identify individuals at risk of early VH and cognitive impairment, we classified patients with PD by when each symptom appeared relative to diagnosis. Those who reported VH within 5 years after diagnosis formed the Early-VH group (n=122) and those who remained VH-free for the first five years after diagnosis formed the Non-early VH group (n=189). Similarly, Early cognitive impairment (Early-CI, n=130) and non-early cognitive impairment (Non-early CI, n=193) groups were defined using the multi domain cognitive impairment criteria summarised in Supplementary Methods. To identify individuals with higher clinical burden, patients were classified into three clinical subtypes at baseline using a previously validated framework (Figure 1 and Supplementary methods).^5,36^

**Figure 1.**
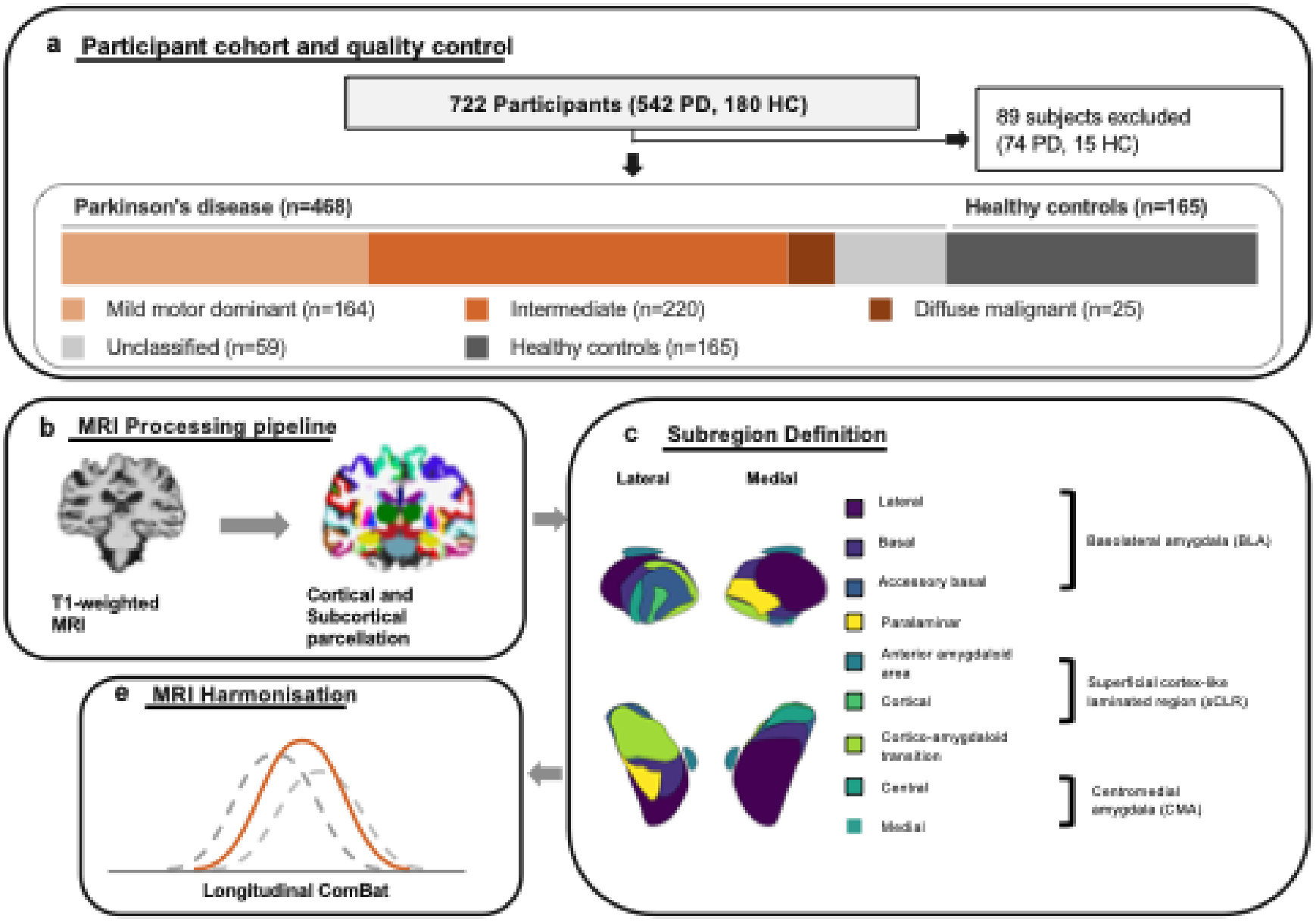
Study cohort and amygdala parcellation scheme. **A.** Participants with Parkinson’s disease (PD) and healthy controls (HC) with structural MRI were selected, with a subset having longitudinal follow-up visits. **B.** The amygdala (highlighted in red) was segmented from each T1-weighted scan and subdivided into nine constituent nuclei, illustrated here in lateral, medial, superior and inferior view: lateral, basal, accessory-basal, anterior amygdaloid area (AAA), central, cortical, corticoamygdaloid transition (CAT), and paralaminar. For downstream analyses, individual nuclei were combined into three canonical amygdala subregions: the basolateral complex (BLA: lateral, basal, accessory-basal, paralaminar nuclei), the superficial cortex-like laminated region (sCLR: AAA, cortical, CAT), and the centromedial complex (CMA: central and medial nuclei).

### Statistical Analysis

Cross-sectional differences in whole-amygdala, subregional and nuclear volumes were tested using Welch’s t-tests for PD versus HC and Kruskal-Wallis tests across clinical subtypes, with Conover post-hoc tests. Demographic and clinical variables were compared between groups using Kruskal Wallis for continuous variables and chi square tests for categorical variables. Longitudinal change was modelled with linear mixed-effects models including participant-specific random intercepts, fixed effects for time (years from each participant’s first MRI), and group or subtype, and their interaction. Within-group time effects tested whether volume changed in each group and the time-by-group (or subtype) interaction tested whether the rate of volume change differed between PD and HC or across subtypes. Estimated marginal means (EMM) were derived at annual timepoints from baseline to Year 4 and were compared using Wald tests. Associations between baseline volume and subsequent onset of VH or cognitive impairment were tested in participants free of the relevant symptom at their first clinical visit, using Cox proportional hazards models (Hazard ratio per SD lower volume) and Kaplan Meier analysis with median split groups. Statistical significance was defined at p_FDR_<0.05 correcting for multiple comparisons using false discovery rate (FDR) applied separately within each predefined analysis corresponding to a specific research question or hypothesis.

## Results

### Participants

The study comprised 633 participants, including 468 individuals with PD and 165 HC. Detailed participant demographics and clinical data are reported in Table 1. The PD and HC groups were similar in age and sex distribution. Compared with HC, participants with PD had poorer global cognition, greater motor impairment, and more severe RBD symptoms, autonomic dysfunction, depressive symptoms and olfactory impairment (all p_FDR_<0.05). Longitudinal MRI was available for 178 participants with PD and 50 HC (Table 1).

**Table 1.** Demographic and clinical characteristics of participants at baseline stratified by clinical subtypes.

| **Variable** | **Healthy Controls (n=165)** | **Parkinson’s Disease (n=468)** | **Parkinson’s Disease (Mild Motor Dominant, n=164)** | **Parkinson’s Disease (Intermediate, n=220)** | **Parkinson’s Disease (Diffuse Malignant, n=25)** |
|---|---|---|---|---|---|
| Age (years) | 61.3±12.0 | 62.4±9.4 | 61.2±9.3 | 62.8±9.7 | 64.8±8.1 |
| Sex (M:F) | 105:60 | 278:190 | 96:68 | 127:93 | 20:5 |
| Education (years) | 16.6±2.9 | 15.7±3.1 | 16.0±3.3 | 15.4±2.9 | 15.8±3.6 |
| Disease duration (years) | NA | 0.9±1.5 | 0.7±1.1 | 0.9±1.0 | 0.8±0.8 |
| **Cognitive Measures** |  |  |  |  |  |
| MoCA total*^ | 28.1±1.5 | 27.0±2.4 | 28.3±1.3<sup>a,b</sup> | 26.2±2.7<sup>a,c</sup> | 25.2±2.7<sup>b,c</sup> |
| TMT-B (seconds)*^ | 70.8±29.9 | 87.9±44.4 | 76.5±47.1<sup>a,b</sup> | 91.5±40.5<sup>a</sup> | 128.9±58.0<sup>b</sup> |
| **Sensory/Motor** |  |  |  |  |  |
| MDS-UPDRS III*^ | 1.1±2.1 | 22.8±10.2 | 17.8±6.9<sup>a,b</sup> | 23.6±9.6<sup>a,c</sup> | 36.3±8.3<sup>b,c</sup> |
| MDS-UPDRS II*^ | 0.5±1.1 | 6.3±4.6 | 4.3±2.8<sup>a,b</sup> | 6.9±4.5<sup>a,c</sup> | 12.6±6.2<sup>b,c</sup> |
| **Questionnaires** |  |  |  |  |  |
| RBDSQ*^ | 2.6±2.3 | 3.3±2.8 | 1.9±1.4<sup>a,b</sup> | 4.0±3.0<sup>a,c</sup> | 6.2±2.5<sup>b,c</sup> |
| SCOPA-Autonomic*^ | 5.5±3.8 | 9.0±5.9 | 6.2±3.1<sup>a,b</sup> | 9.9±5.4<sup>a,c</sup> | 17.8±10.4<sup>b,c</sup> |
| GDS*^ | 1.8±2.0 | 2.3±2.3 | 1.9±1.5<sup>b</sup> | 2.6±2.6 | 3.2±2.8<sup>b</sup> |
| ESS^ | 5.4±3.5 | 5.6±3.8 | 4.8±3.0<sup>a,b</sup> | 6.0±4.0<sup>a,c</sup> | 7.8±4.1<sup>b,c</sup> |
| UPSIT* | 32.6±6.7 | 23.4±7.5 | 23.4±8.2 | 22.9±7.3 | 23.1±7.7 |
| **No. of Follow-ups** |  |  |  |  |  |
| Baseline | 165 | 468 | 164 | 220 | 25 |
| ≥ 2 Scans | 50 | 178 | 72 | 84 | 13 |
| ≥ 3 Scans | 15 | 138 | 58 | 67 | 10 |
| ≥ 4 Scans | 2 | 59 | 24 | 30 | 5 |
| **Follow-up time (yr)** | 1.88±1.26 | 2.70±1.15 | 2.80±1.13 | 2.72±1.12 | 2.85±1.18 |

Continuous variables are presented as mean ± standard deviation. Statistical comparisons across subtypes (Mild Motor-Dominant, Intermediate, Diffuse Malignant) were performed using Kruskal Wallis tests for continuous variables and chi-square tests for categorical variables. Pairwise post-hoc comparisons between subtypes were performed using Conover tests. Clinical subtype could not be determined for participants with incomplete non-motor assessment data required for classification (n=59); these unclassified participants were included in all whole-cohort analyses but excluded from subtype-stratified analyses. \* indicate differences between HC and PD and ^ indicate differences between PD subtypes. Letter markers denote significant post-hoc differences between subtypes: a (Mild Motor Dominant versus Intermediate), b (Mild Motor Dominant versus Diffuse Malignant), c (Intermediate versus Diffuse Malignant). MDS-UPDRS = Movement Disorder Society Unified Parkinson’s Disease Rating Scale Part II & III; MoCA = Montreal Cognitive Assessment; TMT-B = Trail Making Test Part B; RBDSQ = REM Sleep Behaviour Disorder Screening Questionnaire; SCOPA-AUT = Scales for Outcomes in Parkinson's Disease – Autonomic; GDS = Geriatric Depression Scale; ESS = Epworth Sleepiness Scale; UPSIT = University of Pennsylvania Smell Identification Test. Disease duration was calculated from the date of PD diagnosis to the date of baseline MRI.

### Cross-sectional and longitudinal amygdala volumes in PD

At baseline, whole amygdala volumes did not differ between PD and HC (p=0.258), nor did any of the three amygdala subregions. Longitudinally, whole amygdala volume declined significantly in PD (−9.67 mm³/year, p<0.001), and the same pattern held at the subregion level, with significant decline in PD across sCLR (−0.52 mm³/year), CMA (−0.48 mm³/year) and BLA (−1.78 mm³/year, all p_FDR_<0.001), while HC showed no statistically significant volume decline at the whole-amygdala level or within any subregion. A formal Group×time interaction suggested that the whole-amygdala trajectory differed significantly between PD and HC (p=0.005), with only BLA reaching significance within the individual subregions (p_FDR_=0.019).

### Amygdala subregional volumes and early visual hallucinations

Demographic characteristics of the VH groups are detailed in Supplementary Table 1. The Early-VH group had lower baseline CMA volume compared to the Non-early VH (d=−0.33, p_FDR_=0.013), with differences in both the central (d=−0.30) and medial nuclei trending to significance (d=−0.32; both p_FDR_=0.052). The association between CMA volume and early VH remained significant after adjustment for global cognition using logistic regression (MoCA-adjusted OR=1.051, 95%CI [1.015, 1.088], p=0.005).

Longitudinally, whole amygdala declined in both Early VH (β=−7.79 mm³/year, p=0.014) and non-early group (β=−11.32 mm³/year, p<0.001). sCLR, CMA and BLA volumes declined significantly over time in the Non-early-VH group (sCLR β=−0.64 mm³/year, p_FDR_<0.001; CMA β=−0.74 mm³/year, p_FDR_<0.001; and BLA β=−1.94 mm³/year, p_FDR_<0.001) whereas among subregions, only BLA atrophy was significant (β=−1.71 mm³/year, p_FDR_=0.015) in the early VH group. The group-by-time interaction was not significant for any subregions.

To determine when the CMA difference between groups was present, we compared EMM at each annual timepoint (Figure 2). The difference was significant at baseline (Year 0, diff=−3.26 mm³, p_FDR_=0.008) and at Year 1 (diff=−2.56 mm³, p_FDR_=0.018), with the differences attenuating at later follow-ups and no longer statistically significant from Year 2 onwards (Fig 2B; Year 2: diff=−1.86 mm³, p_FDR_=0.091; Year 3: diff=−1.16 mm³, p_FDR_=0.346 and Year 4: diff=−0.46 mm³, p_FDR_=0.707).

**Figure 2.**
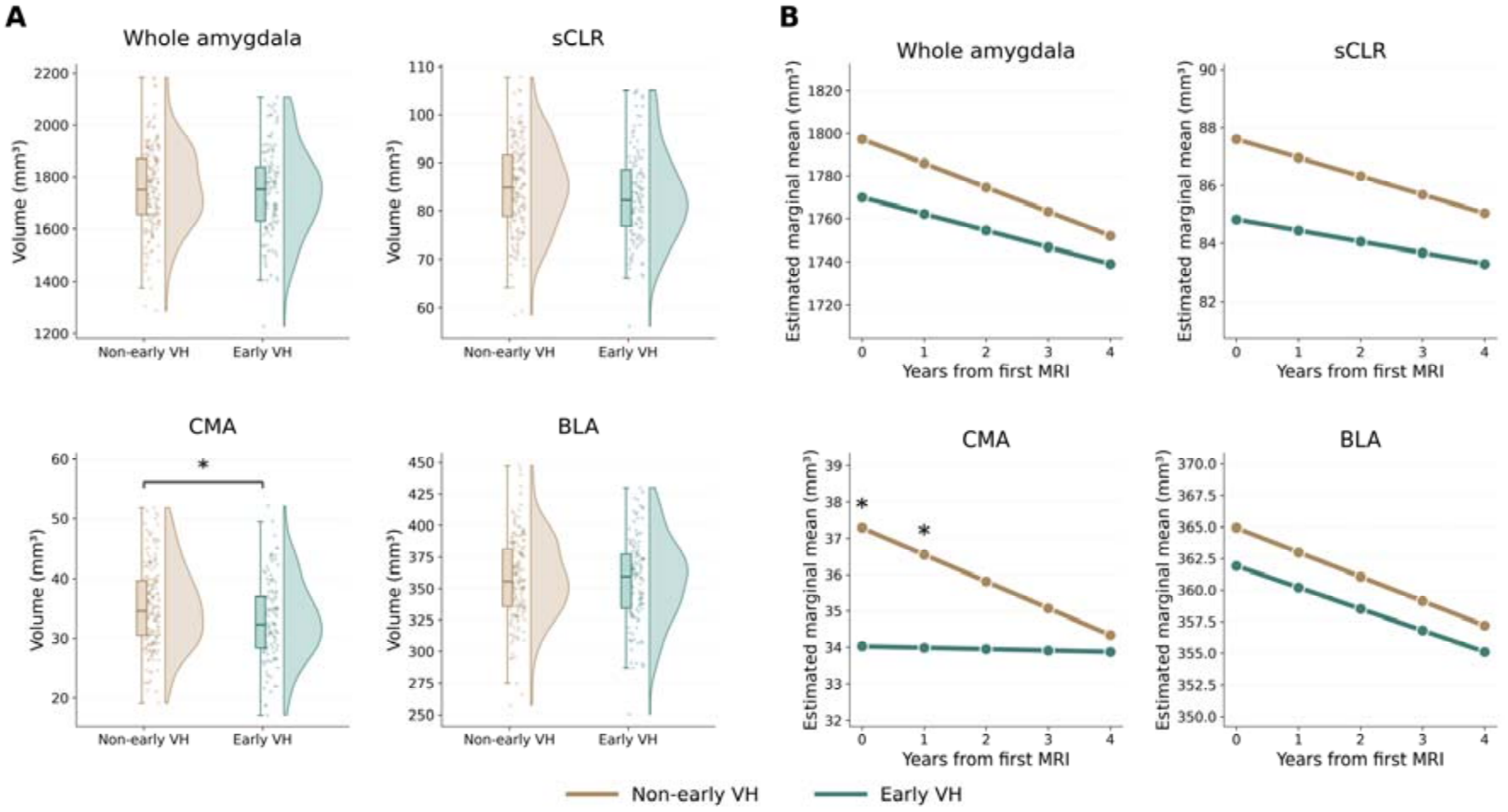
Amygdala volumes in patients with early versus non-early visual hallucinations (VH). **(A)** Cross-sectional raincloud plots showing baseline volume (mm³) for whole amygdala, sCLR, CMA, and BLA in patients with early-onset VH (onset ≤5 years post-diagnosis) versus non-early (≥5 years of follow-up without VH). Boxplots show median and interquartile range; violin plots show the full distribution. Brackets denote significant group differences (Welch’s t-test, * p_FDR_<0.05). **(B)** Estimated marginal means from linear mixed-effects models (region ∼ time×group, random intercept per subject) at years 0–4 from first MRI. * denote timepoints at which the early- and non-early VH groups differed significantly (p_FDR_<0.05).

We tested the robustness of the association using a stricter hallucination threshold (MDS-UPDRS item score ≥2), expecting fewer early-VH cases. The 20 cases had lower baseline CMA volume than the non-early-VH group (*d* =−0.68, *p*_FDR_=0.002), and at a nucleus level this difference was driven by the central nucleus (*d* =−0.79, *p*_FDR_=0.001) including after adjustment for MoCA score (see Supplementary Results).

### Amygdala volumes and early cognitive impairment

Demographic characteristics of Early CI and Non-early CI groups are summarised in Supplementary Table 2. The early-CI group had lower baseline whole amygdala volume than the Non-early-CI group (d=−0.24, p=0.038). Differences between the sCLR (d=−0.26, p_FDR_=0.073) and BLA (d=−0.23, p_FDR_=0.074) were seen at the trend-level but did not reach statistical significance. No difference was observed in the CMA volume.

Longitudinal analyses included 151 participants with repeated imaging. Whole amygdala declined in both groups (Early CI: n=64, β=−10.64 mm^3^/year; and Non-early CI: n=87, β=−9.80 mm^3^/year, both p<0.001), as did each subregion (p_FDR_<0.05) and no significant group-by-time interactions were seen. Within this longitudinal subsample comparisons of EMM showed lower whole-amygdala, sCLR and CMA volumes in the Early-CI group at each annual timepoint from baseline to Year 4 (Figure 3; all p_FDR_<0.05), whereas BLA differences remained at trend level (all p_FDR_=0.067).

**Figure 3.**
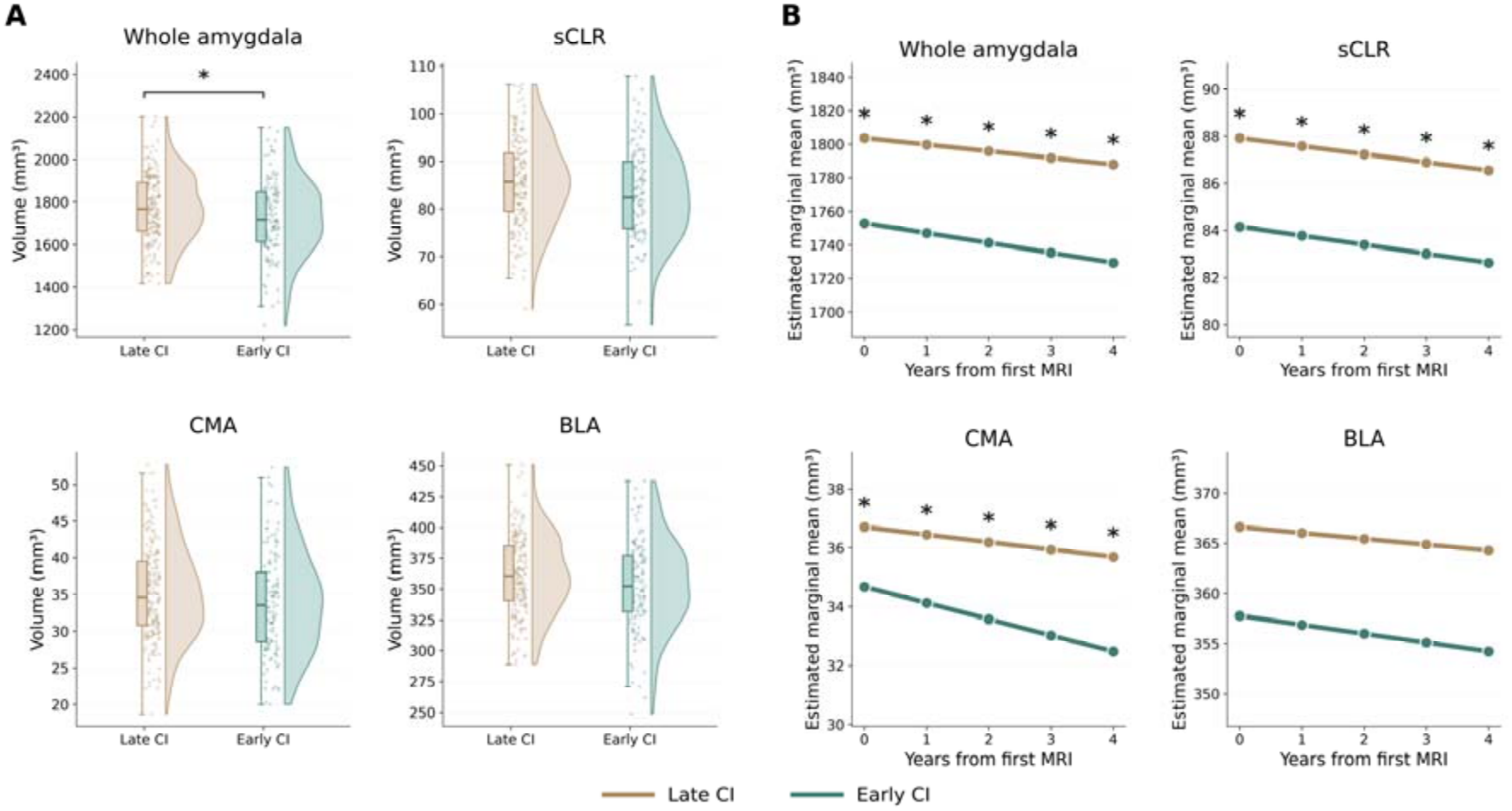
Amygdala atrophy differs by timing of cognitive impairment onset relative to PD diagnosis. **A.** Baseline volume (mm³) for whole amygdala, sCLR, CMA, and BLA, compared between patients whose cognitive impairment emerged within 5 years of diagnosis and those who either developed cognitive impairment later or remained free of cognitive impairment through the 5 years of follow-up. Boxplots show median and interquartile range; violin plots show the full distribution. Brackets mark significant between-group differences (Welch’s t-test, * indicate p_FDR_<0.05). **B.** Model-estimated trajectories (linear mixed-effects models, region ∼ time × group with a random intercept per subject) across years 0–4 from first MRI. * denotes timepoints where the Early and Non-early CI groups EMM differed significantly (p_FDR_<0.05).

### Amygdala subregional volumes predict incident VH and cognitive impairment

Given that amygdala subregions differ between patients developing early symptoms and those who do not, we next examined whether baseline amygdala subregional volumes were associated with subsequent symptom onset in participants free of VH (n=433) or cognitive impairment (n=372) at their first clinical visit (Figure 4). Among the 158 participants who developed VH, lower CMA (HR=1.295 [1.104, 1.519], p_FDR_=0.002) and sCLR (HR=1.288 [1.104, 1.502], p_FDR_=0.002) volumes both predicted incident VH. In median split Kaplan–Meier analyses, participants with lower CMA and sCLR volumes developed VH earlier than those with higher volume (CMA: 8.3 vs 13.1 years, log rank p_FDR_=0.003; sCLR 8.3 vs 13.3 years, log rank p_FDR_<0.001).

**Figure 4.**
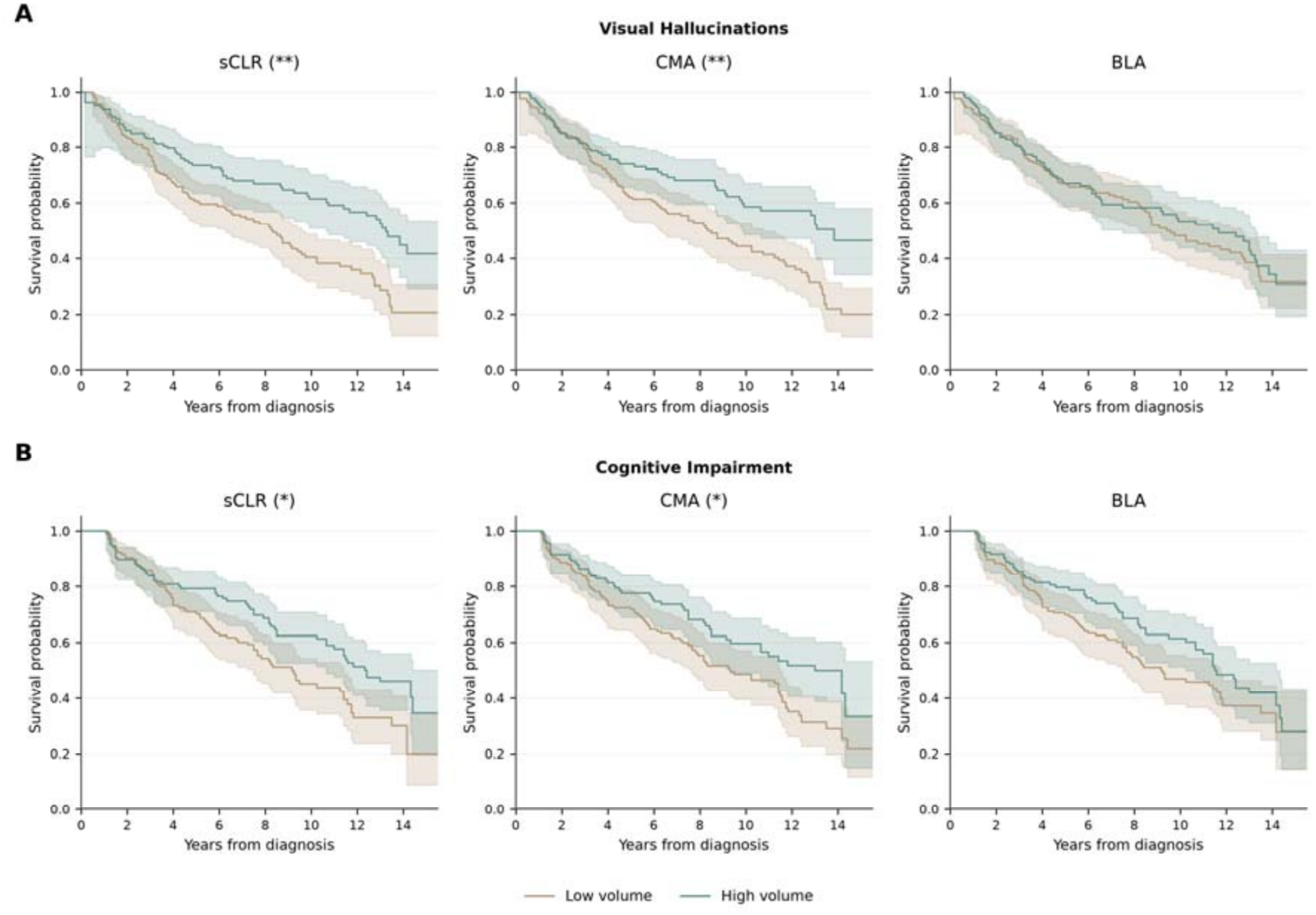
Baseline amygdala subregional volume predicts time to onset of visual hallucinations and cognitive impairment. Kaplan-Meier survival curves showing time from PD diagnosis to incident onset of **A.** visual hallucinations (VH) or **B.** cognitive impairment, stratified by baseline sCLR, CMA, and BLA volume (median split; low vs. high volume). Analyses were restricted to patients who were symptom-free at their earliest clinical assessment and were followed up to 15 years. Shaded bands show 95% confidence intervals. Significance markers denote Cox proportional-hazards results (hazard ratio) per SD lower volume. Statistical significance is denoted by *p_FDR_<0.05, **p_FDR_<0.01, ***p_FDR_<0.001.

Similarly, for cognitive impairment 141 participants developed the outcome during follow up. Only sCLR (HR=1.251 [1.054, 1.484], p_FDR_=0.015) and CMA (HR=1.263 [1.062, 1.501], p_FDR_=0.015) reached significance in the Cox model with lower volume predicting incident cognitive impairment. The median split analysis showed similar separation for sCLR (9.3 vs 12.3 years; log rank p_FDR_=0.037) and CMA (8.3 vs 14.2 years; log rank p_FDR_=0.010).

### Amygdala volumes differ across PD clinical subtypes

To explore whether amygdala involvement also related to broader clinical heterogeneity, we examined subregional volumes across established PD clinical subtypes defined by motor and non-motor features (see Supplementary Methods for details). Among PD participants with sufficient clinical data, 164 were classified as Mild Motor Dominant (Subtype I), 220 Intermediate (Subtype II) and 25 as Diffuse Malignant (Subtype III). Clinical characteristics are summarised in Table 1.

At baseline, all three amygdala subregions differed significantly across clinical subtypes (sCLR and BLA: pFDR=0.001; CMA: p_FDR_=0.023). The Mild Motor-Dominant group had larger subregional volumes than both the Intermediate group (sCLR p_FDR_=0.001, CMA p_FDR_=0.049 and BLA p_FDR=_0.002) and Diffuse Malignant group (sCLR p_FDR_=0.041, CMA p_FDR_=0.049 and BLA p_FDR=_0.023). At the nucleus level, volumes differed significantly across subtypes in eight of the nine nuclei (all p_FDR_<0.05), with the medial nucleus the only exception (p_FDR_=0.12; Table 2). No subregion showed a significant subtype-by-time interaction after correction for multiple comparisons, although BLA was nominally significant (*χ*²(2)=7.52, p_uncorrected_=0.023).

**Table 2:** Volumes of specific nuclei within the amygdala at baseline stratified by clinical subtype.

| **Variable** | **Parkinson’s Disease (Mild Motor Dominant, n=164)** | **Parkinson’s Disease (Intermediate, n=220)** | **Parkinson’s Disease (Diffuse Malignant, n=25)** |
|---|---|---|---|
| Lateral Nucleus* | 685.5 mm<sup>3</sup> | 671.0 mm<sup>3</sup> | 652.5 mm<sup>3</sup> |
| Basal nucleus* | 457.2 mm<sup>3</sup> | 443.9 mm<sup>3</sup> | 439.7 mm<sup>3</sup> |
| Accessory Basal nucleus* | 268.9 mm<sup>3</sup> | 258.6 mm<sup>3</sup> | 252.7 mm<sup>3</sup> |
| Paralaminar nucleus* | 52.5 mm<sup>3</sup> | 51.1 mm<sup>3</sup> | 51.9 mm<sup>3</sup> |
| Central nucleus* | 48.4 mm<sup>3</sup> | 46.5 mm<sup>3</sup> | 42.7 mm<sup>3</sup> |
| Medial nucleus | 23.6 mm<sup>3</sup> | 22.1 mm<sup>3</sup> | 21.6 mm<sup>3</sup> |
| Cortical nucleus* | 26.6 mm<sup>3</sup> | 25.3 mm<sup>3</sup> | 24.4 mm<sup>3</sup> |
| Anterior amygdaloid area* | 55.2 mm<sup>3</sup> | 54.0 mm<sup>3</sup> | 51.3 mm<sup>3</sup> |
| Cortico-amygdaloid transition* | 179.2 mm<sup>3</sup> | 172.0 mm<sup>3</sup> | 172.3 mm<sup>3</sup> |

Values are mean regional volumes (mm³) after adjustment for total intracranial volume, age, and sex. \* denote nuclei with a significant difference across the three subtypes (Kruskal-Wallis, p<sub>FDR</sub><0.05)

## Discussion

In this large, longitudinally characterised cohort of early-stage PD, we examined whether amygdala subregions showed distinct relationships with clinical manifestations and subsequent symptom onset. Lower baseline CMA volume was associated with early VH and lower baseline CMA and sCLR volume predicted the subsequent onset of both VH and cognitive impairment. These regional associations were observed despite no significant baseline differences in whole amygdala between PD and healthy controls. Longitudinally, whole-amygdala volume declined more rapidly in PD than in controls, with significant volume loss also observed within PD across all three subregions. Volumes of all three subregions were also smaller in participants with intermediate and diffuse-malignant phenotypes. Together, these findings suggest that examining the amygdala at a subregional level may help clarify the anatomical correlates of clinical heterogeneity and susceptibility to hallucinations and cognitive impairment in PD.

### Amygdala volume loss emerges over time in PD

Pathological studies have consistently identified amygdala degeneration in PD.^12–14,23^ However, *in vivo* imaging at early disease has produced mixed findings with some studies reporting structural differences in amygdala^15,32^ and others finding none.^16,37^ In our study, whole amygdala volume did not differ from controls at baseline but declined significantly over follow-up, with a trajectory that diverged from controls. These findings support progressive amygdala degeneration in early PD and suggest that longitudinal assessment may reveal changes that are not apparent in cross-sectional comparisons. All three subregions also declined significantly in volume over follow up within the PD group. In direct comparisons with controls, however, a faster rate of volume loss was evident for the whole amygdala and, among the individual subregions, for the BLA alone. An interpretation of this is that whole-amygdala and BLA volume may follow global PD related progression from early stage.

### Amygdala degeneration and visual hallucinations

Prior subregion-level imaging of the amygdala in PD has linked selective nucleus-level atrophy to cognitive impairment,^24,28^ depression,^26^ and subregional hypoconnectivity to a broader range of other non-motor symptoms.^38^ VH remain comparatively underexplored in this literature despite their strong links to amygdala pathology established in post-mortem studies.^12–14,23^ Here, patients with PD who developed early VH showed significantly lower CMA volume. Notably, this difference diminished over follow-up as CMA volume remained stably low in Early VH but declined in the Non-early-VH group, with significant between-group differences confined to baseline and Year 1. When we applied a stricter hallucination threshold, the baseline CMA difference was larger and was most pronounced in the central nucleus. Among participants initially free of VH, smaller baseline CMA and sCLR volumes were each associated with earlier hallucination onset. Together, these findings suggest that amygdala subregional integrity is associated with the timing of VH emergence.

Stereological work in non-demented PD has linked VH to greater basolateral Lewy body burden without differences in neuronal loss according to hallucination status.^12^ However the clearest volumetric difference in our cohort involved the CMA. Given that the CMA serves as a major output complex of the amygdala and receives extensive input from other subregions, one plausible explanation for our findings is that CMA volume loss reflects deafferentation through degeneration of axonal input from neighbouring regions. These include projections from the lateral and basal nuclei of the BLA to the central nucleus. Pathological changes within the BLA could therefore contribute to structural changes in the CMA through disruption of these connections, even without substantial loss of basolateral neuronal cell bodies. This dissociation between the pathological accumulation and structural loss has precedent in Lewy body disease^3,39,40^. For instance, multimodal imaging of the noradrenergic system in PD has demonstrated pronounced terminal loss relative to imaging markers of locus coeruleus cell-body degeneration.^41^ Volumetric MRI findings cannot distinguish deafferentation from local neuronal loss or other tissue changes. Future studies combining imaging and neuropathological assessment should examine the relationships between Lewy pathology, axonal and synaptic integrity, and subregional atrophy to clarify the underlying mechanism.

### Olfactory and centromedial amygdala volume and subsequent cognitive impairment

Amygdala involvement in cognitive impairment showed a different pattern from that seen in VH. At baseline, early VH was associated with a focal CMA difference, however, early cognitive impairment was associated with a lower whole amygdala volume, with sCLR and BLA differences at trend level at baseline. Longitudinally, all regions declined at similar rates in both the Early-CI and Non-early-CI groups, so the volume deficits in Early CI groups persisted from baseline to Year 4. Despite these differences, lower baseline sCLR and CMA volumes predicted both cognitive impairment and VH. These findings suggest that these subregions reflect a shared vulnerability to non-motor progression, while the timing and distribution of amygdala involvement distinguish the two symptoms.

These findings partly agree with previous cross-sectional work identifying smaller cortico-amygdaloid transition area and sCLR volumes in PD with cognitive impairment.^28^ Although longitudinal changes in the amygdala subregions have been understudied in PD, similar findings have been reported in other neurodegenerative conditions. Basolateral and superficial amygdala volume loss is greater in semantic dementia than in other frontotemporal dementia variants and Alzheimer’s disease (AD).^30^ Along the AD continuum, cognitively healthy older adults who later converted to mild cognitive impairment (MCI) showed lower basolateral and superficial volumes years before conversion^27^ and in stable-MCI, central, medial, and cortical nucleus volume correlated with memory.^25^ Some studies have also reported null findings at subregional level between cognitively normal, amnestic MCI, and AD groups despite hippocampal atrophy.^29^ This literature suggests that superficial amygdala involvement may be relevant to cognitive dysfunction across disorders, although its clinical associations depend on the population and disease stage examined.

Deafferentation again offers one plausible explanation for the sCLR findings. The sCLR receives its principal input from the olfactory bulb and anterior olfactory nucleus,^20,22^ structures affected early by Lewy pathology in PD.^6,42^ The association between lower baseline sCLR volume and subsequent cognitive impairment warrants further investigation of olfactory-limbic circuitry in cognitive progression in PD and raises the intriguing possibility that amygdala subregions may differentiate phenotypes and track cognitive correlates across PD and dementia cohorts.

### Amygdala atrophy and broader clinical burden in PD

Beyond their associations with VH and cognitive impairment, amygdala subregional volumes differed across clinical subtypes defined by motor and non-motor burden.^5^ By definition, the diffuse-malignant and the intermediate subtype carry the greatest overall clinical burden, including autonomic dysfunction.^5,36^ In our study, all three subregions were smaller in both the Intermediate and Diffuse-Malignant groups than in the Mild Motor-Dominant group. This pattern suggests that amygdala involvement is broadly shared across subtypes with greater clinical burden. However, the present subtype associations were cross-sectional and BLA in particular, showed only a trend towards a subtype difference in rate of decline. Prior functional work in PD has linked BLA hypoconnectivity specifically to autonomic dysfunction, fatigue, and impulsivity.^38^ Of note, BLA harbours the highest concentration of Lewy bodies of any amygdala subregion at post-mortem in non-demented PD.^12^ However, the absence of subregional specificity in the present data suggests that subtype differences reflect a more global amygdala vulnerability. Because the subtypes are defined by motor and non-motor features that themselves relate to amygdala function, these associations describe the distribution of amygdala involvement across clinical burden. Whether amygdala volume, and BLA, in particular relates to symptom burden in prodromal and advanced disease remains an important next question. This is particularly relevant given that autonomic dysfunction and RBD, which are features contributing to the subtype classification, can precede motor onset by years.

### Limitations and Future Directions

Strengths of this study include its large, well-phenotyped, early-stage PD cohort with longitudinal follow-up, and novel assessment of anatomically defined amygdala subregions. Several limitations also require consideration. First, the VH status was derived from the MDS-UPDRS item, which provides limited characterisation of symptom frequency and phenomenology. A dedicated instrument, such as the NPI or PsyQ, could clarify whether the regional associations differ according to symptom frequency, severity and character. Second, longitudinal MRI was available for only a subset of participants, and the Diffuse-Malignant subtype was small (n=25), limiting the precision of longitudinal and subtype comparisons. Replication in larger cohorts with more complete imaging follow-up would help establish the robustness of these findings and whether subregional changes differ across clinical trajectories.

MRI-derived volumes cannot distinguish neuronal loss from changes in neuropil or afferent input, and segmentation of small nuclei is limited by image resolution. Studying prodromal and more advanced disease would establish when subregional changes emerge and how their clinical associations evolve. Finally, independent validation and assessment of added value beyond established clinical predictors are needed before these measures can be considered for individual risk stratification.

## Data availability

The data, code, protocols, and key lab materials used and generated in this study are listed in a Key Resources Table alongside their persistent identifiers at https://doi.org/10.5281/zenodo.25140004. The analysis code is available at https://doi.org/10.5281/zenodo.25140469. No new primary data were collected in this study. Participant-level clinical and imaging data are available to qualified researchers from the Parkinson’s Precision Medicine Initiative (PPMI; RRID:SCR_006431) at https://www.ppmi-info.org/access-data-specimens/download-data after application and agreement to the PPMI Data Use Agreement.

## Ethics Approval

All participants gave written informed consent according to the Declaration of Helsinki, and ethics approval was obtained from the local institutional boards.

## Acknowledgements

AK is supported by the Australian Rotary Health of Belconnen 50^th^ Anniversary PhD scholarship (SC4968). JA and AI are recipients of the Australian Postgraduate Award. LC is the recipient of the Bierzonski Burczyk Foundation Postgraduate Research Scholarship. GMH is supported by a NHMRC Investigator grant (2034292). GMH also receives National Health and Medical Research Council of Australia [Investigator Grant 1176607]. RLR is supported by an NHMRC Emerging Leadership Grant (GNT2010064). SJGL is supported by a National Health and Medical Research Council Leadership Fellowship (1195830) and has received research funding from the Michael J. Fox Foundation and the Australian Research Council, as well as consulting for Pharmaxis Ltd. EM is supported by a National Health and Medical Research Council Emerging Leadership Fellowship (2008565), the U.S. Department of Defense Congressionally Directed Medical Research Program Early Investigator Grant (PD220061) and the University of Sydney Horizon Fellowship.

PPMI—a public-private partnership—is funded by the Michael J. Fox Foundation for Parkinson’s Research and funding partners, including AbbVie, Alamar Biosciences, Aligning Science Across Parkinson’s (ASAP), Arrowhead Pharma, Arvinas, AskBio, BIAL, BioArctic, Biohaven, BlueRock Therapeutics, Bristol Myers Squibb, Calico Labs, Capsida Biotherapeutics, Critical Path Institute, DaCapo Brainscience, Denali, Edmond J. Safra Foundation, Eli Lilly, Gain Therapeutics, GE Healthcare, Genentech, GSK, Insitro, Johnson & Johnson Innovative Medicine, Lundbeck, Merck, Neumora, Neuron23, Novartis, Olink, Regeneron, Roche, Sanofi, Tenvie, UCB, Vanqua Bio, Voyager Therapeutics, The Weston Family Foundation.

We are grateful to all participants and caregivers for their time and contributions to this study.

## Author Contributions

Author roles included: conception and design of the study (AK, EM); data acquisition, curation, analysis (AK, LC, JA, AI, SJGL, EM); interpretation of data (AK, EM); drafting of the manuscript and preparation of figures (AK, EM); critical revision and final approval of manuscript and/or figures (AK, LC, JA, AI, GMH, RLR, SJGL, EM). All authors declare accountability for the work contained in the manuscript. AK and EM are responsible for the overall study as guarantors.

